# Bilateral and side-dependent thalamocortical reorganization in temporal lobe epilepsy

**DOI:** 10.64898/2026.12.29.26371654

**Authors:** Guozheng Wang, Aobo Chen, Mengdie Cao, Yaotian Gao, Zhiqiang Zhang, Xiaosong He

**Affiliations:** Department of Psychology, University of Science and Technology of China, Hefei 230026, China; Department of Neurosurgery, The First Affiliated Hospital of USTC, Division of Life Sciences and Medicine, University of Science and Technology of China, Hefei, Anhui, China; Engineering Quality Education Center, Hefei University of Technology, Hefei, Anhui, China; Department of Diagnostic Radiology, Jinling Hospital, Medical School of Nanjing University, Nanjing 210002, China

**Keywords:** temporal lobe epilepsy, thalamus, functional connectivity, global signal, lateralization, neuromodulation

## Abstract

The thalamus is a hub of the temporal lobe epilepsy network and a stimulation target, but whether it changes on both sides or only on the side of seizure onset is unsettled. Both may be true. A single measure of connectivity cannot separate the two, and if the thalami are unequal in healthy people, a loss on the stronger side can make them look alike.

In this single-centre cross-sectional study, we separated the two kinds of change in resting-state functional magnetic resonance imaging of 109 healthy controls (mean age 24.7 years, 46 female), 168 patients with temporal lobe epilepsy enrolled for hippocampal sclerosis (89 left, 79 right; mean age 29.3 years, 80 female) and 148 patients with generalized or extratemporal epilepsy. Coupling was the correlation of each thalamus with the global signal. Thalamocortical connectivity was decomposed, without diagnostic labels, into nine patterns common to both thalami; the mean of left and right scores shows change shared by both sides, their difference change tied to one side.

Both thalami were less coupled to the global signal in patients than in controls (difference in *r* −0.068, 95% confidence interval −0.096 to −0.040), slightly more so on the side of onset; most other subcortical structures shared this loss. Both also expressed more of a pattern in which the anterior thalamus is anticorrelated with visual cortex (share 4.47 percentage points higher, 2.25 to 6.70; family-wise *P* = 0.001). On the side of onset, the pulvinar was less connected with the default network, and a posterior–default pattern was weaker than in controls (share 4.69 percentage points lower, 1.44 to 7.94), also in patients without hippocampal atrophy; its asymmetry differed between left and right temporal lobe epilepsy (*P* < 0.001). This pattern is normally stronger on the left, so the thalami were nearly equal in left temporal lobe epilepsy. Both pattern changes held without global signal regression. The changes shared by both sides were not detected in other epilepsies. The nine patterns separated left from right epilepsy modestly (leave-one-out area under the curve 0.69, 0.61 to 0.77); adding the posterior–default pattern and coupling did not significantly improve conventional indices (0.81, 0.75 to 0.87, against 0.77).

In this cohort, the thalamus was altered at two levels in temporal lobe epilepsy, one shared by both sides and one tied to the side of onset. The second is easily missed: symmetry does not show that the thalamus is spared.

## 1 Introduction

Temporal lobe epilepsy (TLE) is a disorder of distributed networks,^1^ and the thalamus is their principal node outside the temporal lobe.^2^ It loses volume, usually more on the side of the focus;^3,4^ its anterior, mediodorsal and pulvinar nuclei are recruited during temporal-lobe seizures;^5–7^ and stimulating its anterior nucleus reduces focal seizures.^8^ Which side is altered matters for treatment: the anterior nucleus is stimulated on both sides, although seizures usually arise on one, whereas the pulvinar has been stimulated on the side of onset.^9^

Functional imaging has not settled whether the thalamic change is bilateral or lateralized. Thalamocortical functional connectivity (FC) is mostly reported as reduced,^10,11^ although increases have been found in lateral and pulvinar nuclei,^12^ and in the largest thalamic analysis so far, a multicentre preprint, the reductions were nearly symmetric and similar in left and right TLE.^13^ Other studies point to the side of onset, with reductions confined to the ictal hemisphere in some patients,^10^ redistributed mediodorsal connections in others,^14^ lateralizing information in hippocampal and thalamic FC^15,16^ and differences between left and right TLE in the thalamus^17^ and in large-scale networks.^18,19^

Part of this disagreement may lie in the measure. The thalamus takes part in fluctuations that the whole brain shares, and it has its own connections with particular cortical networks; FC reflects both. The shared part is captured by the global signal, the average signal of the whole brain, which carries arousal-related fluctuations that involve the basal forebrain and the thalamus^20,21^ and contributes less to limbic temporal and midbrain regions in TLE.^22^ Because it is usually regressed out before connectivity is measured (global signal regression, GSR),^23^ a change in how closely the thalamus follows it goes unseen.

Another part may lie in how the two sides are compared. Thalamic connections may change on both sides alike or on one side only, and the second is easily misread, because functional networks are not symmetric even in healthy people.^24^ If a pattern of connections is normally stronger in one thalamus, a loss on that side makes the two thalami more alike, whereas the same loss on the other side sets them further apart. Comparing the thalami of patients only with each other, or decomposing the hemispheres separately or after flipping them to the side of onset,^25^ does not show which has happened.

Here we measured the two kinds of change separately (Fig. 1A), in one centre with a single protocol (Fig. 1B). Coupling was the correlation of each thalamus with the global signal. For the patterns, we learned one set of thalamocortical components for both thalami, by non-negative matrix factorization (NMF)^26^ of mirror-aligned left and right FC. Every participant then has two scores per component, one per thalamus: their mean measures how strongly both thalami express it (expression), and their difference how it is divided between them (allocation). If TLE changes both thalami, coupling or expression should differ between patients and controls; if the change follows the side of onset, allocation should differ between left and right TLE. We then traced the differences to the connections that carry them, examined other epilepsies and asked whether thalamic asymmetry lateralizes individual patients.

**Fig. 1.**
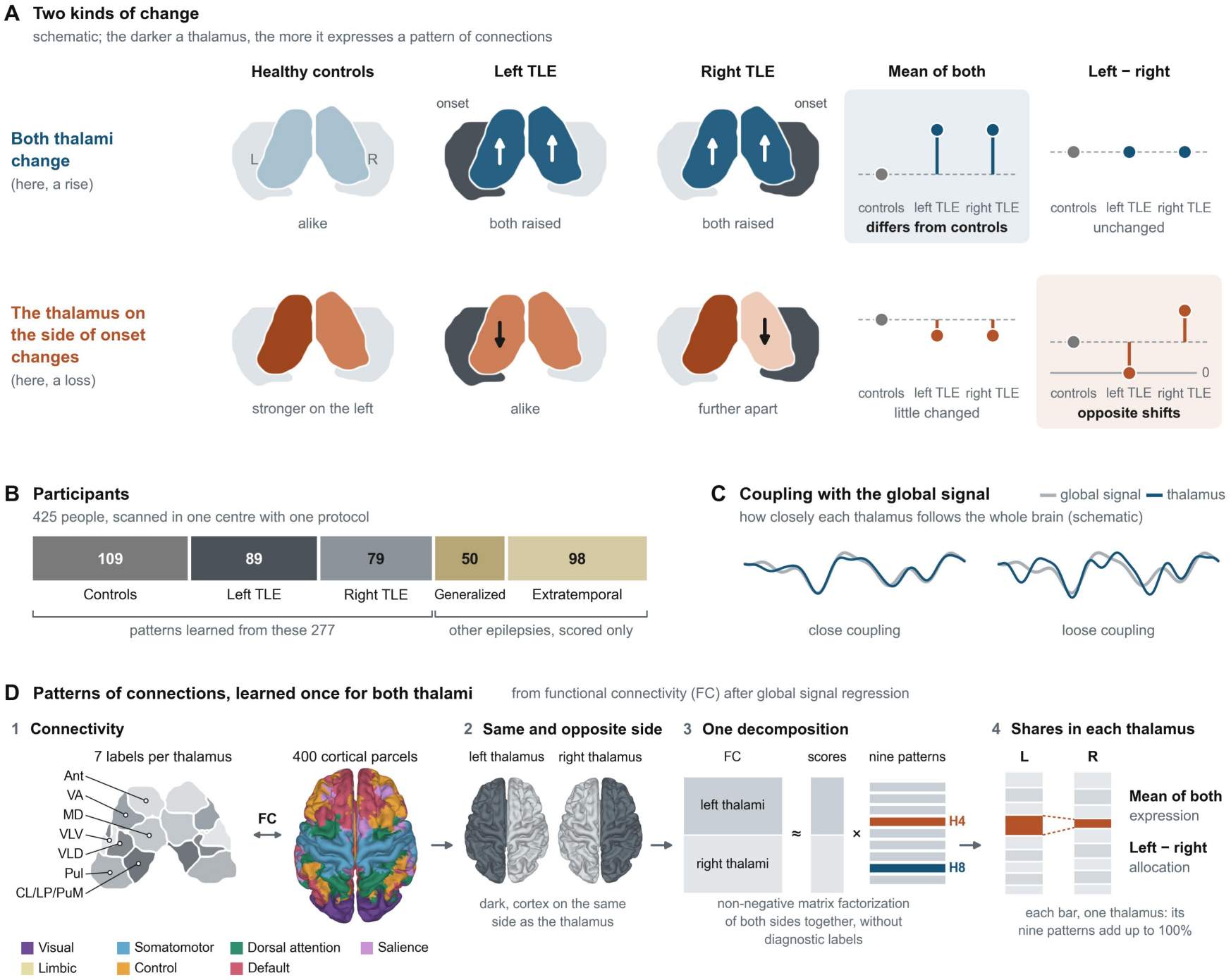
Two kinds of change in the thalamus, and how they were measured. (**A**) The question, as a schematic: the thalami seen from above, between the hippocampi. When a pattern of connections changes in both thalami (top), patients differ from controls in the mean of the two sides, whichever side the seizures start on. When it changes in the thalamus on the side of onset (bottom; dark hippocampus), left and right TLE move in opposite directions in the left − right difference, and the mean changes little. If the pattern is normally stronger on the left, a loss in left TLE makes the two thalami look alike. (**B**) Participants. (**C**) First measure, coupling: how closely the signal of each thalamus follows the average signal of the brain. (**D**) Second measure, patterns of connections. 1, Functional connectivity (FC), after global signal regression, between the seven labels of each thalamus and 400 cortical parcels, coloured by network. 2, Cortex is described as lying on the same side as the thalamus (dark) or on the opposite side, so that the two thalami can be compared. 3, One non-negative matrix factorization of all left and right thalami, without diagnostic labels, gives nine patterns, H1–H9; in colour, the two described in Fig. 3 and examined in Figs. 4 and 5. 4, The shares of the patterns in each thalamus give their expression (mean of both thalami) and their allocation (left − right). TLE, temporal lobe epilepsy; Ant, anterior; VA, ventral anterior; MD, mediodorsal; VLD/VLV, ventral laterodorsal/lateroventral (VLD is in two pieces when seen from above); CL/LP/PuM, central lateral/lateral posterior/medial pulvinar; Pul, pulvinar.

## 2 Materials and methods

### 2.1 Participants

This retrospective cross-sectional study included 277 participants at Jinling Hospital: 109 healthy controls (HC), 89 patients with left TLE (LTLE) and 79 with right TLE (RTLE) (Table 1). All patients had unilateral TLE, diagnosed from the clinical history, seizure semiology, long-term video-EEG and MRI, and were enrolled in the centre’s groups of TLE with left or right hippocampal sclerosis. The side of onset was the side recorded by the treating team; on volumetry, 104 of the 168 patients had hippocampal atrophy on that side. Patients with extratemporal, bilateral or multifocal epilepsy, earlier brain surgery or another neurological disorder were not included. Healthy controls had no history of neurological or psychiatric disorder. Patients were older than controls and moved more (Table 1). For comparison, 50 patients with idiopathic generalized epilepsy (IGE) and 98 with MRI-negative extratemporal focal epilepsy (EXE), scanned with the same protocol, were added but not used to learn the components.

**Table 1.** Participants.

| Characteristic | HC | LTLE | RTLE | IGE | EXE |
|---|---|---|---|---|---|
| n | 109 | 89 | 79 | 50 | 98 |
| Age, years, mean (SD) [n] | 24.7 (5.5) [109] | 28.7 (10.5) [86] | 30.0 (9.9) [79] | 25.6 (8.2) [50] | 20.1 (7.0) [98] |
| Female, n / sex recorded | 46 / 109 | 40 / 88 | 40 / 79 | 14 / 50 | 44 / 97 |
| Mean framewise displacement, mm, mean (SD) | 0.166 (0.093) | 0.217 (0.128) | 0.210 (0.103) | 0.211 (0.111) | 0.195 (0.097) |
| Censored fraction, mean | 0.029 | 0.061 | 0.060 | 0.070 | 0.047 |
| Retained volumes, mean | 233 | 233 | 229 | 223 | 232 |
| Age at onset, years, median (quartiles) [n] | — | 18.7 (8.2–23.9) [87] | 18.9 (9.5–25.2) [77] | 15.8 (13.1–20.0) [50] | 13.1 (9.3–16.1) [96] |
| Epilepsy duration, years, median (quartiles) [n] | — | 9.7 (1.5–18.7) [89] | 10.2 (4.8–17.5) [77] | 6.2 (2.1–11.4) [50] | 5.0 (1.5–9.9) [96] |
| Antiseizure medications, median (quartiles) [n] | — | 2.0 (1.0–2.0) [43] | 2.0 (1.0–2.5) [43] | 1.0 (0.0–2.0) [37] | 1.0 (1.0–2.0) [62] |
| Hippocampal atrophy on the side of onset, yes / no | — | 48 / 41 | 56 / 23 | — | — |

The study was approved by the ethics committee of Jinling Hospital. All participants, or the parents or guardians of minors, gave written informed consent, in accordance with the Declaration of Helsinki.

### 2.2 Imaging and connectivity

Resting-state functional MRI (fMRI) was acquired at 3 T with eyes closed on a Siemens Trio (TR 2.0 s, TE 30 ms, 250 volumes; two software versions, B15 and B17). Data were preprocessed with fMRIPrep^27^ and XCP-D:^28^ removal of the first 10 volumes, 36-parameter nuisance regression including the global signal, band-pass filtering at 0.01–0.08 Hz and censoring of volumes with framewise displacement above 0.5 mm. FC was the Fisher *z*-transformed Pearson correlation between 14 thalamic labels (seven per hemisphere) of a diffusion-based atlas^29^ and 400 cortical parcels,^30^ averaged over each participant’s runs with at least 240 s of retained data. Mean framewise displacement, censored fraction and retained volumes served as quality-control (QC) covariates.

### 2.3 Coupling with the global signal

Coupling describes how closely a region follows brain-wide activity: the Pearson correlation of the region’s own time series with the global signal, both taken after regression of 24 motion parameters (Fig. 1C). For the thalamus it was averaged over labels, runs and both sides. Mean thalamocortical FC was compared in the same way without GSR, first with the denoising of the coupling measure (also with coupling as a covariate) and then with white-matter and CSF regression and the band-pass filter added step by step. The relation of coupling to the component scores was estimated by partial correlation within groups and by adding it to the main model.

To ask whether a change was specific to the thalamus, we also computed coupling for the cortex, striatum, pallidum, hippocampus, amygdala and cerebellum, as Fisher *z* averaged within each region and over both sides. Two primary contrasts tested whether the TLE − HC difference was larger in the thalamus than in the cortex, and than in the mean of the four other subcortical structures. All 456 parcels were also compared one by one (false discovery rate 0.05).

### 2.4 Components shared by both thalami

The cortical targets of the two thalami were aligned by reflection across the midline, so that for either thalamus a target is ipsilateral or contralateral to the seed (Fig. 1D). Positive FC and negative FC (anticorrelation) entered as separate non-negative features,^31^ which retains the opposition between networks. The left and right observations of the 277 participants were factorized together by NMF into nine components (consensus of eight random seeds), without diagnostic labels. The components were then fixed, and each participant’s left (*L*) and right (*R*) observations were projected onto them by non-negative least squares, so that a component means the same on both sides. Components are numbered H1 to H9, roughly by decreasing share of a thalamus’s profile; the Results centre on H8 (association–visual) and H4 (posterior–default). This decomposition was selected from 81 settings (connectivity representation and number of components), with the group differences taken into account; *P* values are corrected within it, and the two main differences were also found with six to twelve components.

For each component, *C* = (*L* + *R*)/2 measures bilateral expression and *D* = *L* − *R* the allocation between the thalami. Both were computed on raw scores (arbitrary units, a.u.) and on relative scores, the share of a component in the total expression of the same side (percentage points, pp). *D* keeps anatomical sides: a loss on the side of onset lowers it in LTLE and raises it in RTLE. A negative difference LTLE − RTLE therefore means a relative loss on the side of onset, a positive one a relative gain. Allocation in healthy people was also measured in 98 adults of a public dataset, matched with the controls for age and sex.^32^

### 2.5 Contribution of individual connections

Each score is a weighted sum of features, so every group effect divides exactly into the contributions of 196 cells: seven thalamic labels × seven cortical networks^33^ × ipsilateral or contralateral cortex × positive or negative FC. A cell’s share is its contribution over the whole effect and can be negative; intervals come from 1,000 bootstrap resamples.

### 2.6 Robustness and relearned components

The main model was repeated with further covariates (age and sex; asymmetry of thalamic or hippocampal volume); with software version as a stratum, after ComBat harmonization by software version^34^ and within each version; with one examination per participant and without two patients whose scans were labelled postoperative, although no resection cavity was visible; in a subsample matched 1:1 on framewise displacement; and without GSR. The number of components was varied from 4 to 12. The components were also learned again in 20 bootstrap samples and in ten folds that each left out a tenth of the participants, who were then scored with components learned without them. The cortical fields of the components with group differences were compared with the principal FC gradient^35^ and 20 other cortical maps against three spatial null models.

### 2.7 Arousal, structural damage and relations between the changes

To examine arousal, the two main component effects were estimated in 60-s windows of higher and lower alertness within each run, by an fMRI index,^36^ and the components were scored in a public EEG–fMRI dataset of healthy adults awake or asleep.^37^ To examine structural damage, the effects were estimated in patients with and without hippocampal atrophy (hippocampal volume on the side of onset, relative to intracranial volume, more than 2 SD below the control mean). In the 245 participants with diffusion MRI, fibre bundle capacity, the summed SIFT2 weight of the streamlines,^38^ was compared left against right along the main pathway of H4, from the posterior thalamus to ipsilateral default cortex outside the temporal lobe, and along control pathways to temporal and to visual and somatomotor cortex. Within the thalamus, the effects were localized voxel by voxel. In the patients, they were related to each other, to coupling and to hippocampal atrophy by partial correlation (seven pairs, family-wise correction), H4 also to hippocampal FC, and both to epilepsy duration, age at onset and the number of antiseizure medications.

### 2.8 Lateralization of individual patients

LTLE and RTLE were classified by L2 logistic regression without tuning, with leave-one-out cross-validation: for each of the 168 patients, the components were learned again from the other 276 participants without diagnostic labels, and the classifier was trained on the other 167 patients. The primary feature set was the relative and raw *D* of all nine components (18 features); the others, also fixed in advance, included one component selected in each training set, H4 alone, the left − right difference in direct thalamocortical FC (98 features) and hippocampal volume asymmetry. The *D* of H4 was also combined with the left − right difference in coupling (three features).

We then compared these measures with four indices usually computed from resting-state fMRI, each taken as a left − right difference: mean thalamocortical FC (without GSR; as a check, also with the denoising of the coupling measure); FC of the hippocampus with the thalamus^15^ and with the posterior cingulate and precuneus parcels of the default network^39^ on its own side; and the amplitude of low-frequency fluctuations (ALFF) in the hippocampus and amygdala, relative to the whole brain.^40^ Each index ranked the patients without a classifier (FC expected lower and ALFF higher on the side of onset), and all four entered the same leave-one-out classifier. Two comparisons were specified before this analysis was run, each judged by its 97.5% bootstrap interval: the H4 share of the patient left out against mean thalamocortical FC, and the four indices with H4 and coupling against the four alone.

### 2.9 Statistical analysis

Linear models included group and the QC covariates; tests were two-sided and used *t* statistics with HC3 standard errors (271 residual degrees of freedom in the main model). Family-wise *P* values came from 5,000 restricted Freedman–Lane permutations^41^ within blocks of data quality. All nine components were tested, and the maximum statistic, with correction for the number of contrasts, gave family-wise *P* values within three families covering raw and relative scores: patients (the mean of LTLE and RTLE) against controls in *C* (18 tests); LTLE against RTLE in *D*, together with each patient group against controls in *C* (54 tests); and LTLE against RTLE in *C* (18 tests). Unless stated otherwise, *P* is the family-wise *P*, with a threshold of 0.05; outside these families, each *P* is labelled as family-wise (over the outcomes tested together) or uncorrected (for multiple testing; parametric or from permutations). Where a change is given by the side of onset, each thalamus was compared with the same thalamus of the controls, unless a comparison between the two sides or between left and right TLE is named. In coupling and in the share of H8, the patients with TLE were also compared directly with IGE and EXE, with and without age and sex in the model. Areas under the curve (AUC) have bootstrap intervals and permutation *P* values. Brackets give 95% confidence intervals.

## 3 Results

### 3.1 Both thalami and most other subcortical structures are less coupled to brain-wide activity

We first measured how closely each thalamus follows the global signal. Around its peaks, the thalamic signal rose at the same time as in controls but less (Fig. 2A). Over whole scans, coupling was lower in patients (difference in *r* −0.068, −0.096 to −0.040), to a similar degree in left and right TLE (Fig. 2B). It was lower in both thalami, somewhat more on the side of onset (−0.077) than on the other (−0.059; left against right TLE, uncorrected *P* < 0.001; Fig. 2C); this difference between the sides was not detected with thalamic volume asymmetry in the model. The lower coupling held after matching on head motion, with each covariate and with a global signal from cortical grey matter only.

**Fig. 2.**
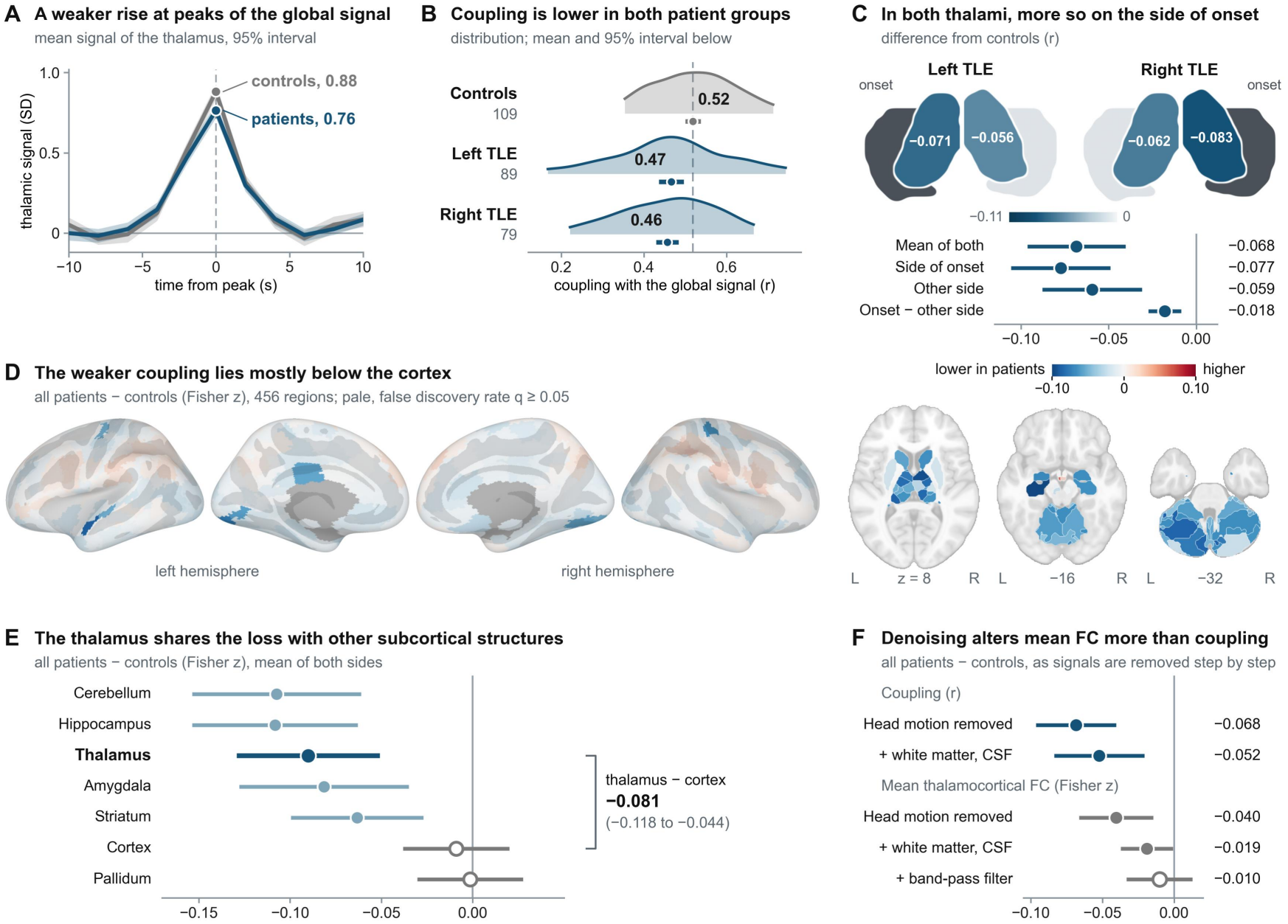
The thalamus follows brain-wide activity less closely in temporal lobe epilepsy. The loss affects both thalami and most other subcortical structures. Estimates with 95% intervals; open symbols, interval includes zero. (**A**) Thalamic signal (mean of the 14 labels, in SD) around peaks of the global signal, in 107 controls and 161 patients (nine participants had no usable peak). (**B**) Coupling with the global signal, mean of both thalami: distribution in each group (kernel density between the 2.5th and 97.5th percentiles) and, below it, the unadjusted mean with its interval; dashed line, mean of the controls. (**C**) Difference from controls, adjusted for head motion and data quality: in each thalamus by group (darker blue, larger loss; dark hippocampus, side of onset) and, below, in all patients for the mean of both thalami and by side. The last row compares the two sides; it is half of the difference between left and right TLE in left − right coupling. (**D**) All patients − controls in each of 456 regions, on the cortical surface and in axial sections through subcortical structures and the cerebellum (*z* in mm, Montreal Neurological Institute space); pale, not significant at a false discovery rate of 0.05; 12 of the 14 thalamic labels and 9 of the 400 cortical parcels are significant. (**E**) The same difference averaged by region, in Fisher *z*: the loss of the thalamus, −0.068 in *r* as in C, is −0.090 here; blue and filled, family-wise *P* < 0.05 (dark blue, the thalamus). The bracket compares the loss in the thalamus with that in the cortex. (**F**) Coupling and mean thalamocortical functional connectivity (FC) as signals are removed step by step: head motion, then white-matter and cerebrospinal fluid (CSF) signals and, for mean FC, frequencies outside 0.01–0.08 Hz; no global signal regression. TLE, temporal lobe epilepsy.

The loss was mostly subcortical. After correction for multiple testing, coupling was lower in 12 of the 14 thalamic labels but in only 9 of the 400 cortical parcels (Fig. 2D). The striatum, hippocampus, amygdala and cerebellum likewise followed the global signal less closely (*P* ≤ 0.004 for each), whereas no difference was detected in the pallidum or in the cortex as a whole (Fig. 2E). The loss was larger in the thalamus (Fisher *z* −0.090) than in the cortex (−0.009; difference −0.081, −0.118 to −0.044; *P* < 0.001), but not detectably larger than in the other subcortical structures (−0.026, −0.063 to 0.010).

Mean thalamocortical FC, the usual summary, depended on the denoising. Processed in the same way as coupling, it was lower in patients as well (−0.040, −0.066 to −0.015). Removing white-matter and CSF signals halved this difference (−0.019, −0.037 to −0.001) but left most of the loss of coupling (−0.052, −0.084 to −0.021), and after additional band-pass filtering, no difference in mean FC was detected (Fig. 2F). With coupling in the model, the first of these reductions disappeared, and the estimate lay slightly above zero (0.016, 0.003 to 0.029).

### 3.2 One pattern changes in both thalami, another with the side of onset

Because a mean cannot show whether some connections weaken while others strengthen, we decomposed the FC of both thalami together, after GSR, into one set of nine components. Each pairs a set of thalamic labels with positive FC to some cortical networks and anticorrelation with others (Fig. 3A).

**Fig. 3.**
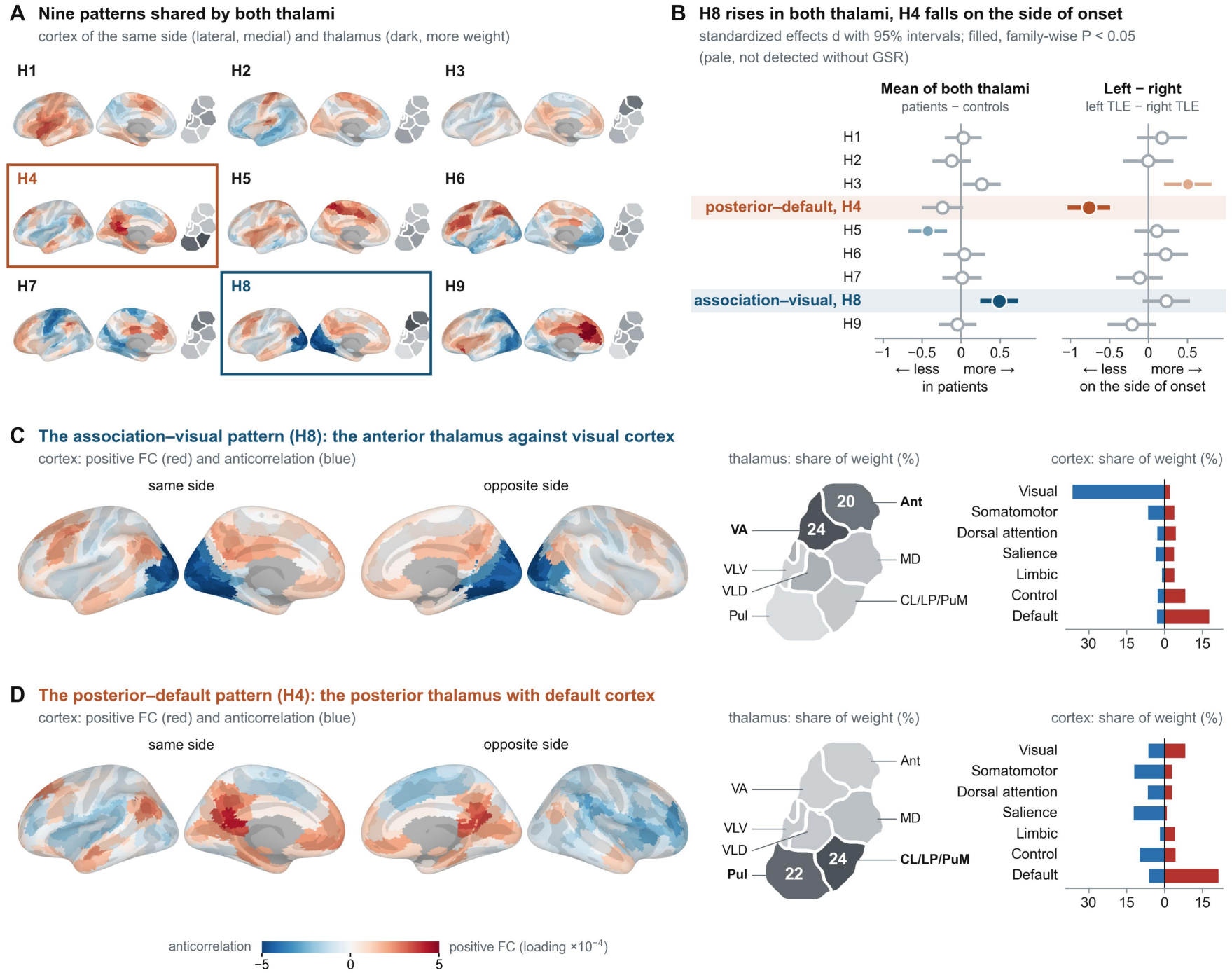
Of nine patterns of thalamocortical connections, one changes in both thalami and another with the side of onset. The first (H8) sets the anterior thalamus against visual cortex, the second (H4) links the posterior thalamus with default cortex. (**A**) The nine patterns, H1–H9: net weight of the cortex on the same side as the thalamus (red, positive functional connectivity, FC; blue, anticorrelation; one colour scale for all maps, with values beyond it in the end colours) and weight of the seven thalamic labels (left thalamus from above; darker, more). (**B**) Group differences of every pattern after global signal regression (GSR), as standardized effects *d* with 95% intervals. Left, patients − controls in the mean of both thalami; right, left TLE − right TLE in the left − right difference, negative when there is less of the pattern on the side of onset. Filled, family-wise *P* < 0.05; pale and filled, H5 and H3, whose differences were not detected without GSR. (**C**) The association–visual pattern and (**D**) the posterior–default pattern in detail: cortex on the same side as the thalamus and on the opposite side; share of the weight carried by each thalamic label; and share by cortical network, separately for positive FC (red) and anticorrelation (blue), together 100%. Anterior thalamus, the labels Ant and VA; posterior thalamus, Pul and CL/LP/PuM; association cortex, mainly the default and control networks. Thalamic labels as in Fig. 1; TLE, temporal lobe epilepsy.

All nine were compared at two levels, the expression that both thalami share and the allocation between them, and at each level one component stood out (Fig. 3B). The first, H8, joins the anterior thalamus to default and control cortex and sets it against visual cortex (Fig. 3C), in line with the principal FC gradient from unimodal to transmodal cortex (Spearman ρ = 0.69). This association–visual pattern made up 11.0% of thalamic expression in patients and 6.5% in controls (difference 4.47 pp, 2.25 to 6.70; *P* = 0.001). The second, H4, joins the posterior thalamus to default cortex, against salience and somatomotor cortex (Fig. 3D). The left − right difference in this posterior–default pattern was smaller in left than in right TLE (−8.72 pp, −11.84 to −5.60; *P* < 0.001). The shared change thus centres on the anterior thalamus and the side-dependent one on the posterior.

Both differences held without GSR (2.37 and −7.73 pp), when participants were scored with components learned without them (3.00 and −8.30 pp; Figs. 4D and 5D), and in decompositions with six to twelve components. Two further differences were less stable: the allocation of H3 differed between left and right TLE, in favour of the side of onset (*P* = 0.037), and H5 was lower in both thalami (*P* = 0.007), but neither was detected without GSR.

**Fig. 4.**
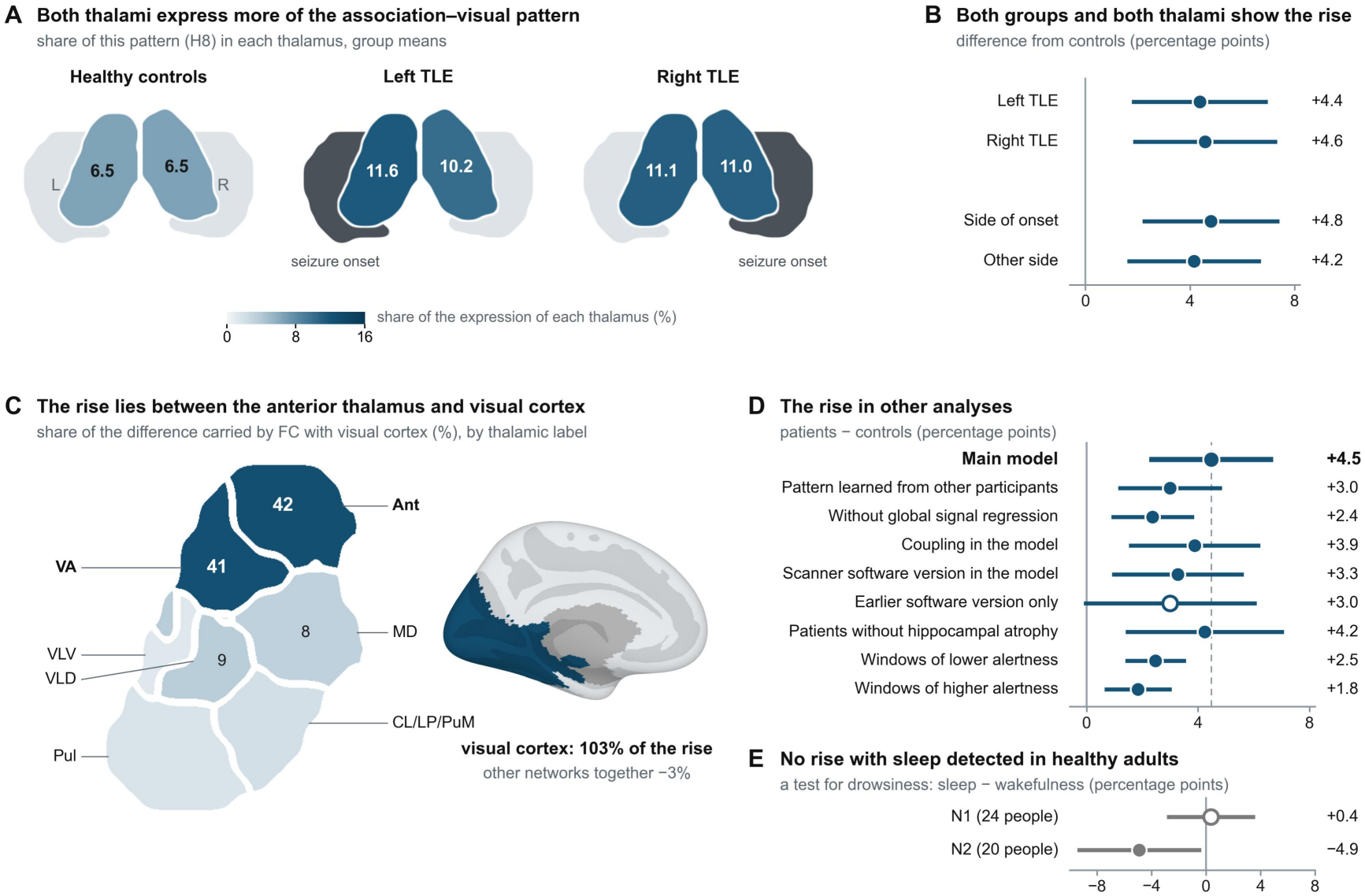
Both thalami express more of the association–visual pattern (H8) in temporal lobe epilepsy. The rise is of similar size in left and right TLE and on both sides, and comes mainly from the anterior thalamus and visual cortex. Estimates after global signal regression, unless stated otherwise, with 95% intervals; open symbols, interval includes zero. (**A**) Share of the pattern in the total expression of each thalamus, group means from the main model; dark hippocampus, side of onset. (**B**) Difference from controls in left and in right TLE (mean of both thalami) and, in all patients, in the thalamus on the side of onset and in the opposite one (joint intervals over the two sides). (**C**) Connections that carry the rise: percentage of the difference due to functional connectivity (FC) of each thalamic label with visual cortex; only the four largest are printed. The shares of all labels and networks add up to 100%; single ones can be negative. (**D**) The difference in the main model (dashed line) and in other analyses: patterns learned without the participants who were scored; no global signal regression; coupling as a covariate; scanner software version as a stratum; only the earlier software version; only patients without hippocampal atrophy; 60-s windows of lower and of higher alertness, in which the share is smaller in all groups. (**E**) A test for drowsiness: change of the share from wakefulness to sleep stages N1 and N2 in healthy adults of a public dataset;^37^ the lower share in N2 was not significant after Holm correction (*P* = 0.072). Thalamic labels as in Fig. 1; TLE, temporal lobe epilepsy.

### 3.3 Both thalami express more of a pattern that sets the anterior thalamus against visual cortex

A change that reflects the disease as a whole rather than its focus should be of similar size in left and right TLE and in both thalami. The rise of the association–visual pattern met this expectation (Fig. 4A and B). Its share did not differ detectably between left and right TLE (−0.20 pp, −3.20 to 2.81), and it was raised in the thalamus on the side of onset (4.80 pp) as in the opposite one (4.15 pp).

The rise came mainly from visual cortex, largely through its anticorrelation with the anterior and ventral anterior labels (Fig. 4C); three of the 196 cells accounted for half of it. Temporal cortex, where the seizures start, contributed less: without it, 87% of the difference remained, against 61% without visual cortex.

Lower vigilance also strengthens the opposition between the signals of the thalamus and sensory cortex,^42^ but the rise was present in windows of both higher and lower alertness (Fig. 4D), and no rise with sleep was detected in healthy adults (Fig. 4E). Within a scan, the share also fluctuated more in patients than in controls.

Weaker coupling explained little of the rise: with coupling in the model, the difference was 13% smaller (3.88 pp, 1.51 to 6.24; Fig. 4D). Nor did the rise require hippocampal atrophy (4.25 pp in patients without it).

### 3.4 On the side of onset, the pulvinar is less connected with the default network

Unlike the association–visual pattern, the posterior–default pattern (H4) changed with the side of onset. In healthy people, it is stronger in the left thalamus: its share there was 5.02 pp larger than in the right thalamus in our controls (2.83 to 7.22), and 4.68 pp larger in 98 matched healthy adults of a public dataset (2.47 to 6.90). In left TLE, this difference was 4.93 pp smaller than in our controls (1.80 to 8.05; family-wise *P* = 0.010), which left the two thalami nearly equal; in right TLE, it was 3.79 pp larger, short of family-wise significance (0.60 to 6.98; *P* = 0.080; Fig. 5A). Across all patients, the share was lower in the thalamus on the side of onset than in the same thalamus of controls (−4.69 pp, −7.94 to −1.44); no change was detected on the other side (−0.33 pp, −3.72 to 3.05; Fig. 5B).

**Fig. 5.**
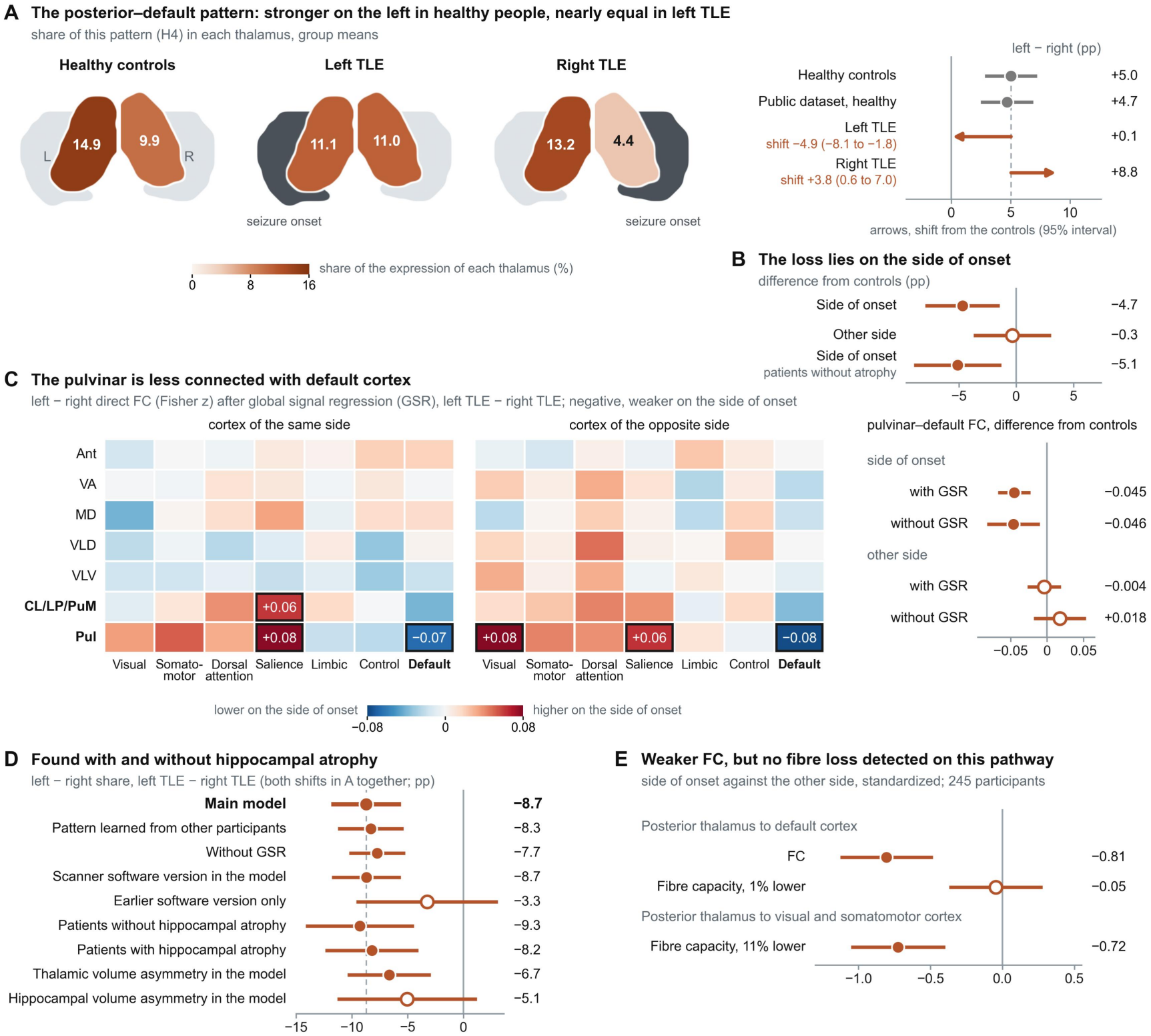
The posterior–default pattern (H4) is weaker on the side of onset. In healthy people it is stronger in the left thalamus, so that in left temporal lobe epilepsy the two thalami look alike. Estimates after global signal regression (GSR), unless stated otherwise, with 95% intervals; open symbols, interval includes zero. (**A**) Share of the pattern in the total expression of each thalamus, group means from the main model (dark hippocampus, side of onset), and its left − right difference, also in 98 matched adults of a public dataset.^32^ Arrows, shift of the patient groups from the controls (dashed line), printed with its interval beside them. (**B**) Difference from the same thalamus of the controls, on the side of onset and on the other side (joint intervals over the two sides); last row, only the 64 patients without hippocampal atrophy. (**C**) Direct functional connectivity (FC), without decomposition, by thalamic label and cortical network: left TLE − right TLE in the left − right difference, which adds up the shifts of both groups. Framed, family-wise *P* < 0.05 over all 98 cells; the higher FC of the pulvinar with salience and visual cortex was not detected without GSR. Right, FC of the pulvinar (label Pul) with the default cortex of both hemispheres: difference from the same thalamus of the controls, on the side of onset and on the other side (joint intervals), with and without GSR. (**D**) Left TLE − right TLE in the left − right difference of the pattern, that is, both shifts of A together, in the main model (dashed line) and in other analyses: pattern learned without the participants who were scored; no GSR; scanner software version as a stratum; only the earlier software version; only patients without or with hippocampal atrophy on volumetry; asymmetry of thalamic or of hippocampal volume in the model. (**E**) Function and structure in the participants with diffusion MRI (81 controls, 86 with left and 78 with right TLE): FC and fibre bundle capacity (summed weight of the streamlines) between the posterior thalamus and default cortex of the same side outside the temporal lobe, and capacity toward visual and somatomotor cortex. Standardized differences between the sides, negative when lower on the side of onset; percentages, loss of capacity. Thalamic labels as in Fig. 1; TLE, temporal lobe epilepsy; pp, percentage points.

The loss centred on the connections between the pulvinar and default cortex. In direct FC, which does not depend on the decomposition, these were weaker than in controls on the side of onset, with GSR (Fisher *z* −0.045, −0.067 to −0.023) and without it (−0.046, −0.082 to −0.010), and no change was detected on the other side (Fig. 5C). In controls, they were about equally strong on both sides (left − right 0.003, −0.011 to 0.017), so the normal asymmetry is one of the pattern as a whole, not of these connections. Relative to the other side, FC of the pulvinar with salience and visual cortex was stronger after GSR, but showed no detectable difference without it (0.001, −0.030 to 0.033). All voxel pairs that passed the family-wise threshold lay in the pulvinar region, and, like the rise of the association–visual pattern, the change hardly involved temporal cortex. The difference in H3 also came mostly from the pulvinar.

The change did not require hippocampal atrophy. In the 64 patients without it, the share on the side of onset was 5.12 pp lower than in controls (1.31 to 8.93; Fig. 5B). The difference between left and right TLE was of similar size in these patients and in the 104 with atrophy (−9.28 and −8.21 pp; Fig. 5D), and −7.83 pp in 34 patients without atrophy whose two hippocampi were also similar in volume. It held with thalamic volume asymmetry in the model (−6.66 pp, −10.40 to −2.92) but was no longer detected with hippocampal volume asymmetry (−5.05 pp, −11.31 to 1.20), which in these patients almost coincides with the side of onset.

In the 245 participants with diffusion MRI, the weaker FC and the loss of fibres were found along different pathways. Along the main pathway of the posterior–default pattern, FC was clearly lower on the side of onset relative to the other side, but no loss of fibre bundle capacity was detected (1% lower, 5.9% lower to 4.7% higher; Fig. 5E). Toward visual and somatomotor cortex, capacity was 11% lower (6% to 15%), detectably only in right TLE.

### 3.5 The bilateral changes were not detected in other epilepsies

Neither bilateral change was detected in generalized or extratemporal epilepsy, nor did the asymmetry of the posterior–default pattern differ detectably from that of controls (Fig. 6A). Compared directly, with age and sex in the model, coupling was lower in TLE than in generalized and extratemporal epilepsy (uncorrected *P* = 0.006 and 0.012). The share of the association–visual pattern was higher than in extratemporal epilepsy (uncorrected *P* = 0.016) but not detectably higher than in generalized epilepsy (uncorrected *P* = 0.15).

**Fig. 6.**
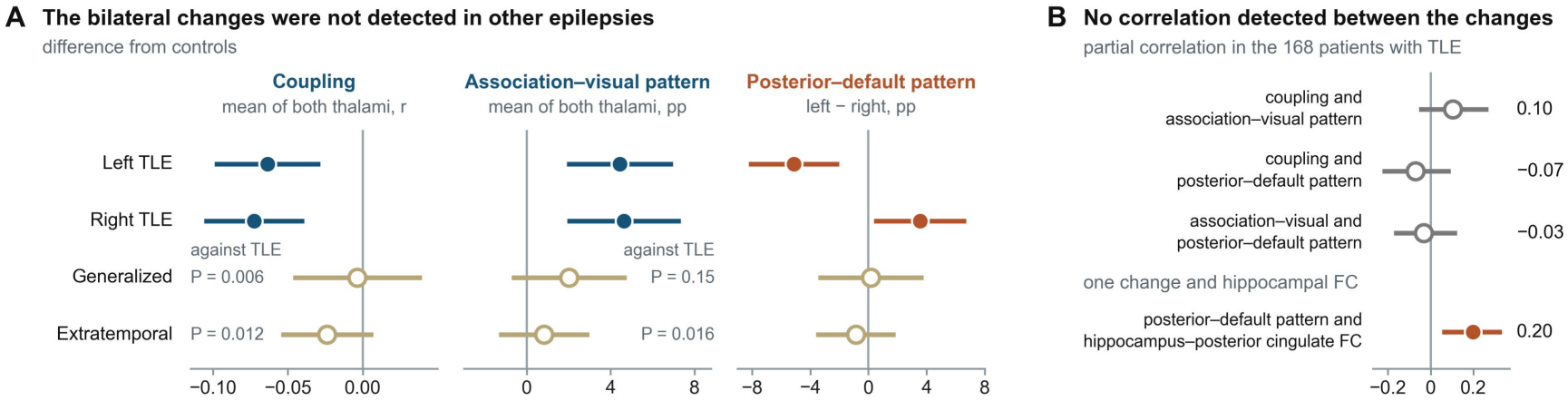
The bilateral changes were not detected in other epilepsies, and no correlation among the three changes was detected in TLE. Estimates with 95% intervals; intervals and *P* values are uncorrected; open symbols, interval includes zero. (**A**) Difference from controls in the three measures in left and right TLE and in generalized and extratemporal epilepsy, from one model with all five groups. *P* values, direct comparison with all patients with TLE, with age and sex in the model; none was made for the posterior–default pattern; the side of onset in extratemporal epilepsy was not recorded. (**B**) Partial correlations in the 168 patients with TLE. First three rows, between coupling and the association–visual pattern (each the mean of both thalami) and the posterior–default pattern (left − right difference, its sign set by the side of onset); for coupling and the posterior–default pattern, higher values mean a larger loss. Last row, between the posterior–default pattern and functional connectivity (FC) of the hippocampus with the posterior cingulate and precuneus, both as left − right differences. TLE, temporal lobe epilepsy; pp, percentage points.

Among the patients, no two of the three changes were detectably correlated (Fig. 6B). The loss of the posterior–default pattern was weakly correlated with lower FC between the hippocampus and the posterior cingulate and precuneus on the side of onset (partial *r* = 0.20, 0.05 to 0.33; uncorrected *P* = 0.010); no such relation was detected in controls. The share of neither pattern was detectably related to the degree of hippocampal atrophy, epilepsy duration, age at onset or the number of antiseizure medications (*P* ≥ 0.068).

### 3.6 The posterior–default pattern carries information on the side of onset in single patients

Thalamic connectivity alone lateralized the patients better than chance. With components relearned without each patient, all nine together gave an AUC of 0.69 (0.61 to 0.77; *P* = 0.001; Fig. 7A), and the component selected in every training set was H4. On its own, this pattern did nearly as well as all 98 direct connections together (0.70 against 0.74); with the left − right difference in coupling added, it reached 0.75 (Fig. 7A and B). For comparison, hippocampal volume asymmetry gave 0.989 in these patients, who were enrolled for hippocampal sclerosis, and thalamic volume asymmetry 0.88.

**Fig. 7.**
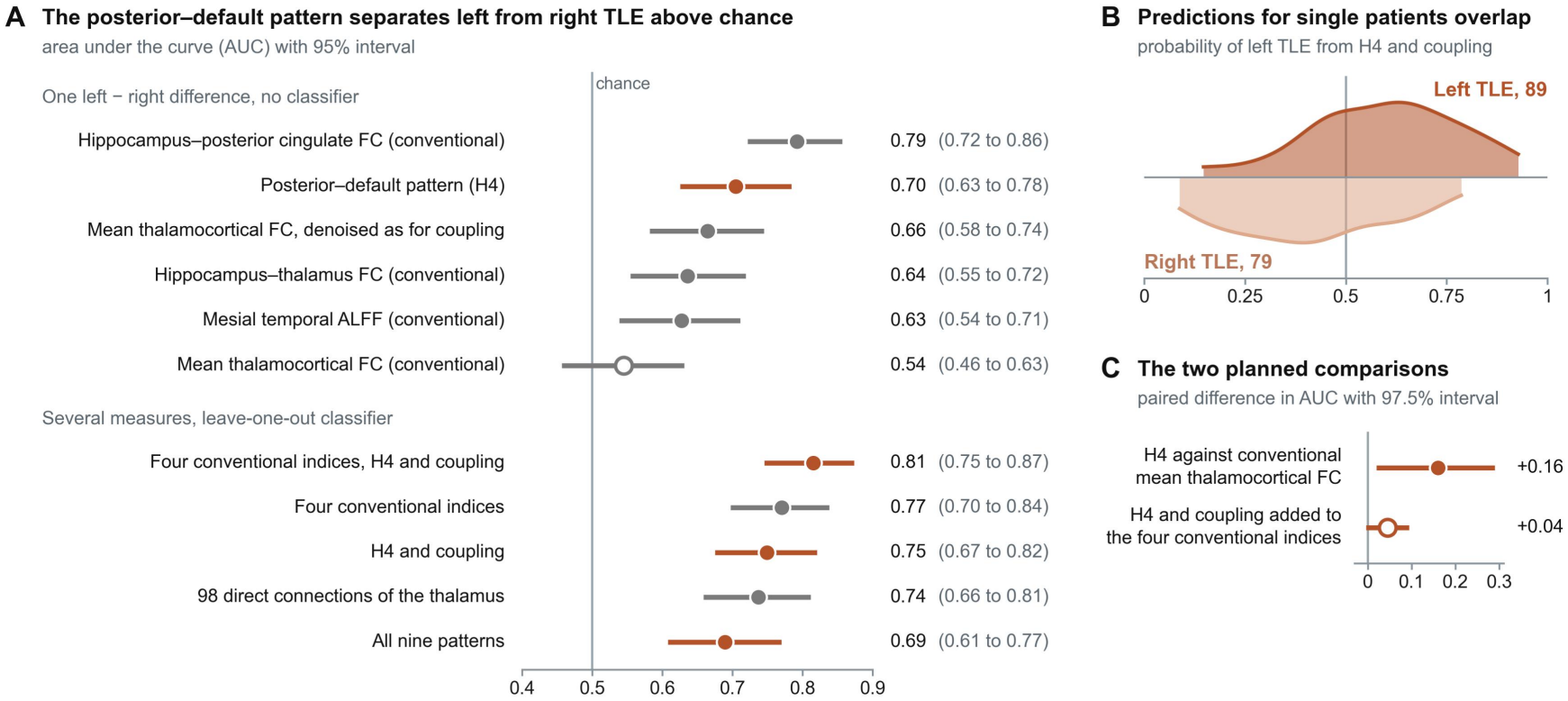
The posterior–default pattern separates left from right temporal lobe epilepsy in single patients better than chance. Together with coupling and four conventional indices, it reaches an area under the curve (AUC) of 0.81, not significantly better than these indices alone (0.77). (**A**) AUC in the 168 patients, with 95% bootstrap intervals. Top, one left − right difference at a time, ranked without a classifier in the direction expected on the side of onset; the pattern was scored with components learned without the patient. Bottom, several measures in a logistic regression with leave-one-out cross-validation. The four conventional indices are marked; rust, measures of this study, alone or added to them. (**B**) Probability of left TLE predicted for each patient left out, from the posterior–default pattern (H4) and coupling; density between the 2.5th and 97.5th percentiles. (**C**) The two comparisons specified before they were run: paired differences in AUC with 97.5% intervals. Open symbols, interval includes chance (A) or zero (C). TLE, temporal lobe epilepsy; FC, functional connectivity; ALFF, amplitude of low-frequency fluctuations in the hippocampus and amygdala. Posterior cingulate includes the precuneus.

The strength of thalamocortical connectivity, as usually computed, carried little of this information. Ranked without a classifier, the share of the posterior–default pattern separated the patients better than mean FC (0.70 against 0.54; difference 0.16, 97.5% interval 0.02 to 0.29; Fig. 7C). With the denoising of the coupling measure, mean FC was more informative (0.66), and the pattern was then not detectably better (difference 0.04, −0.06 to 0.14).

The best conventional index came from close to the focus: the FC of the hippocampus with the posterior cingulate and precuneus (0.79; Fig. 7A). Adding the posterior–default pattern and coupling to the four conventional indices brought no significant gain (0.81 against 0.77; difference 0.04, 97.5% interval −0.004 to 0.094).

## 4 Discussion

Whether TLE changes the thalamus on both sides or only on the side of seizure onset has mostly been treated as an either–or question. In our patients both were true, for different aspects of thalamic connectivity. Whichever side the seizures came from, both thalami followed brain-wide activity less closely than in controls, and both expressed more of a pattern that sets the anterior thalamus against visual cortex. On the side of onset, the pulvinar was also less connected with the default network. Thalamic connectivity is thus not simply reduced in TLE but altered at two levels, one shared by both thalami and one tied to the side of onset. The change on the side of onset is easily missed, because the two thalami are unequal in health: the pattern that links the posterior thalamus with the default network is normally stronger on the left, and its loss there makes the two look nearly equal.

### 4.1 Changes shared by both thalami

Both thalami were less coupled to brain-wide activity, slightly more so on the side of onset, where thalamic atrophy may contribute. The striatum, hippocampus, amygdala and cerebellum were less coupled as well, and an earlier study of TLE found the same in limbic temporal and midbrain regions.^22^ A change this wide suggests a common source rather than local damage by the focus. The basal forebrain, part of the arousal system that drives some of these fluctuations,^21^ is a plausible one. In monkeys, inactivating it weakened the fluctuations shared by the cortex of the same side but left the layout of the resting-state networks almost unchanged.^20^ In TLE, its connections with the rest of the brain are weaker on both sides,^43^ just as thalamic coupling was here. Basal forebrain connectivity recovers after surgery, and that with frontoparietal cortex more so in patients who become seizure-free.^44^ If these connections account for the weaker thalamic coupling, the coupling should also recover once seizures are controlled.

The other shared change involves the anterior thalamus. In the association–visual pattern, the anterior thalamus is positively correlated with association cortex and negatively with visual cortex. Both thalami expressed more of this pattern in patients, mainly because the anterior thalamus was more strongly anticorrelated with visual cortex. Earlier studies of the whole thalamus and of the central lateral nucleus found this anticorrelation to be weaker instead,^45,46^ so the direction may depend on the patients and on their state during the scan. One such influence could be the posterior alpha rhythm. With eyes closed, stronger alpha activity goes with a higher signal in the anterior thalamus and a lower one in visual cortex,^47^ so larger swings of the rhythm would sharpen their opposition. The pattern did fluctuate more within the scan in patients; simultaneous EEG could show whether alpha activity is the reason.

### 4.2 The change on the side of onset

On the side of onset, the thalamus expressed less of the posterior–default pattern, in which its posterior part is positively correlated with the default network; no change was detected in the opposite thalamus. The main reason was that the pulvinar on the side of onset was less connected with this network. In healthy people, the medial pulvinar is linked with the default network,^48^ and in patients the loss against controls was clearest at a medial site. Relative to the other side, its connections with salience and visual cortex were not detectably weaker.

The hippocampus showed a similar difference. Relative to the other side, its FC with the posterior default network was also weaker on the side of onset, and the two differences were weakly correlated across patients. The two structures are closely linked. The medial pulvinar is connected with the temporal lobe^49^ and responds strongly when the posterior hippocampus is stimulated,^50^ so a disturbance that starts in the hippocampus could reach the pulvinar and draw both away from the default network. The disturbance could also lie in the default network itself, which interictal discharges briefly deactivate in TLE but not in extratemporal epilepsy.^51^ EEG–fMRI could test whether both changes cluster around such discharges.

### 4.3 Structural damage and seizure spread

Hippocampal atrophy is unlikely to explain the whole change on the side of onset. Patients without it showed the same loss of the posterior–default pattern, and left and right TLE differed even among those whose two hippocampi were similar in size. The difference remained with thalamic volume asymmetry in the model but was no longer detected with hippocampal volume asymmetry, so hippocampal damage may contribute. A loss of fibre capacity was found elsewhere, toward visual and somatomotor cortex; none was detected along the pathway to default cortex, where FC was weaker.

Seizure spread could be a further cause, one that would link the change on the side of onset with those shared by both thalami. In intracranial recordings,^7^ seizures that arose in the hippocampus or amygdala more often reached the pulvinar of the same side before the anterior nucleus. Seizures that became bilateral, and most that impaired awareness, soon involved both nuclei on both sides. The two levels could thus reflect early spread to the pulvinar on the side of onset and wider spread to both thalami. If so, the pulvinar should be altered most in patients whose seizures reach it early.

### 4.4 Why earlier studies may have disagreed

Part of the disagreement between earlier studies may come from the normal asymmetry of the thalamus: in healthy people, the posterior–default pattern is stronger on the left, as the default network itself mostly is.^24^ The same loss of this pattern on the side of onset therefore makes the two thalami alike in left TLE but tends to widen the gap in right TLE. If patients’ thalami are compared only with each other, the loss goes unnoticed in left TLE and shows in right TLE, and can pass for a difference in mechanism. Mirroring images so that the side of onset is the same in all patients also mixes the normal asymmetry into the effect of the disease. Comparing each thalamus first with the same thalamus of healthy people makes the loss visible, as it would for any measure that is unequal in health, such as hippocampal volume.^52^

The other part may come from the usual measure, mean FC. When some connections weaken and others strengthen, it depends on which are included, and earlier studies found it lower^10^ or higher.^12^ Unless the global signal is removed, it also contains the activity that the whole brain shares. When only head motion was removed, it was lower in our patients too, but not once coupling was taken into account; the reductions reported without GSR^11,13^ may therefore partly reflect weaker coupling. Studies would be easier to compare if they reported separately how closely the thalamus follows the whole brain, how strongly both thalami express a pattern and how it is divided between them.

### 4.5 Implications for stimulation and lateralization

The change that involves the anterior thalamus was bilateral, and the anterior nucleus is stimulated on both sides.^8^ The change in the pulvinar lay on the side of onset. The medial pulvinar is a newer target;^53^ in a small series, stimulating it on the side of onset made induced seizures milder.^9^ Whether thalamic connectivity before treatment can help to choose the target and the side could be tested in patients who receive stimulation.

Thalamic connectivity also carries information about the side of onset.^16^ In our patients, the posterior–default pattern alone lateralized nearly as well as the direct thalamocortical connections taken together. The volume of the hippocampus remained the best guide, and its FC with the posterior default network the best single functional measure; adding our thalamic measures to the conventional ones brought no significant gain. The next tests are TLE without a visible lesion, where hippocampal volume is less informative, and the outcome of surgery, to which thalamic connectivity has been related.^54^

### 4.6 Limitations

Sclerosis and seizure onset lay on the same side, so their effects cannot be fully separated. The study was cross-sectional and cannot show whether the changes precede the seizures or result from them. Diffusion MRI did not show the known loss of connections between the thalamus and temporal cortex and may also have missed damage to fibres of the posterior thalamus. Respiration and EEG during the scans were not recorded, nor was the spread of seizures, and the number of drugs was known in only about half of the patients, so differences in state and drug effects cannot be excluded; in healthy adults, coupling was lower in N2 sleep. Much of the global signal comes from the cortex, so weaker coupling of the cortex itself may have been missed.

The thalamic labels are not histological nuclei and cannot be equated with stimulation targets. The side of onset in extratemporal epilepsy was not recorded, and the association–visual pattern did not differ detectably between TLE and generalized epilepsy, so it remains open whether the changes are specific to TLE.

### 4.7 Conclusion

In this cohort, the thalamus was altered at two levels in TLE. Both thalami were less coupled to brain-wide activity, as were most other subcortical structures, and both expressed more of a pattern that sets the anterior thalamus against visual cortex. On the side of onset, the pulvinar was less connected with the default network, and the posterior–default pattern, which is normally stronger on the left, was weaker. For such a pattern, the opposite thalamus cannot simply serve as the control: a loss on the stronger side may appear as symmetry.

## Data Availability

Participant-level imaging and clinical data are patient information; reasonable requests can be made to the corresponding author and need the approval of the centre that holds the data. Analysis code and the aggregate source data behind every figure and table will be released in a public repository on publication; the analysis plan is available from the corresponding author on request. The sleep dataset (ds003768) is available from OpenNeuro and the Southwest University Adult Lifespan Dataset from the International Neuroimaging Data-sharing Initiative.

## Data availability

Analysis code and the aggregate source data behind every figure and table will be released in a public repository on publication; the analysis plan is available from the corresponding author on request. Participant-level imaging and clinical data are patient information; reasonable requests can be made to the corresponding author and need the approval of the centre that holds the data. The Southwest University Adult Lifespan Dataset^32^ is available from the International Neuroimaging Data-sharing Initiative and the sleep dataset (ds003768)^37,55^ from OpenNeuro. Robustness analyses and other results that are mentioned without a figure can be obtained from the corresponding author.

## Acknowledgements

Large language models (Claude, Anthropic and GPT, OpenAI) were used under the authors’ direction to assist with the development of analysis code and the preparation of figures. The manuscript was written by the authors and subsequently edited for language and clarity with the assistance of these models. The authors take full responsibility for the content.

